# Frozen Brain Foundation Model Representations of Electroencephalography and 30-Day Mortality After Intracerebral Hemorrhage and Traumatic Brain Injury

**DOI:** 10.64898/2026.12.16.26370692

**Authors:** Peng Chan Huang

## Abstract

**Background/Objective:** Electroencephalography (EEG) is widely recorded after intracerebral hemorrhage (ICH) and traumatic brain injury (TBI), but its contribution to early prognostication is uncertain. Brain foundation models pretrained on large recording collections could provide general-purpose EEG representations without task-specific training. We tested whether frozen representations from the Universal Brain Model (UBM) predict 30-day mortality better than conventional quantitative EEG (qEEG).

**Methods:** Retrospective prognostic study in the Harvard Electroencephalography Database. Adults admitted with ICH or TBI who underwent EEG within 14 days were identified from diagnosis codes at two hospitals. From the last 5 minutes of each of the first 24 recording hours we derived frozen UBM embeddings and 18 qEEG features. Models combining each with structured clinical variables were developed in hospital A and validated once in hospital B under a publicly deposited analysis plan. The primary endpoint was the external area under the receiver operating characteristic curve (AUROC) for UBM plus clinical variables versus qEEG plus clinical variables.

**Results:** Of 1,340 eligible patients, 1,301 were analyzed (795 development, 506 validation; 30-day mortality 19.4% and 16.2%). External AUROCs were 0.696 (95% CI 0.635–0.753) for UBM plus clinical variables and 0.718 (0.658–0.778) for qEEG plus clinical variables (difference −0.022, −0.085 to 0.041; P=0.49), and 0.698 (0.639–0.760) for clinical variables alone. Neither EEG representation improved on clinical variables, although confidence intervals included gains of up to 0.06–0.09. Both combined models were miscalibrated (slopes 0.49 and 0.52). Results were similar for in-hospital and 1-year mortality, within each diagnosis and in sensitivity and post hoc analyses. EEG sampling differed between hospitals; severity scores and imaging were unavailable.

**Conclusions:** Frozen representations from a publicly released brain foundation model, derived from brief EEG samples with simple read-outs, did not improve prediction of 30-day mortality after ICH or TBI over conventional qEEG or structured clinical variables.

## Introduction

Intracerebral hemorrhage (ICH) and traumatic brain injury (TBI) are leading causes of death and disability among patients admitted to neurocritical care. About one-third of patients with ICH die within the first month,^1^ and many deaths follow decisions to limit life-sustaining treatment that are based on an early estimate of prognosis. Because such decisions can themselves determine outcome, inaccurate early prognostication risks becoming self-fulfilling, although the extent to which it does so is debated.^2,3^ Additional objective information that is available early in the hospital course is therefore of value.

EEG is frequently recorded in these patients, often as continuous monitoring and mainly to detect nonconvulsive seizures. Electrographic seizures and periodic discharges are common after ICH and have been associated with neurological worsening and poor outcome,^4,5^ and quantitative and standardized visual EEG features predict outcome after moderate to severe TBI and in mixed cohorts of patients with impaired consciousness.^6–8^ Automated systems now classify ictal–interictal–injury continuum patterns at expert level.^9^ These approaches, however, require either hand-engineered features or models trained for a specific task on expert labels.

Brain foundation models offer an alternative. Such models learn general features of brain signals from many thousands of hours of recordings, mostly without labels, so that a single representation can serve diverse downstream questions with minimal additional training.^10–13^ Models trained on large clinical EEG collections have recently shown diagnostic utility and, after cardiac arrest, prognostic utility,^14,15^ and the Universal Brain Model (UBM) was trained to reconstruct masked segments of brain recordings from up to 526 public studies (113,100 hours, of which 42,300 hours were EEG); a checkpoint trained on a subset of these studies is openly released.^16^ Whether such general-purpose representations capture the prognostically relevant features of the acutely injured brain is uncertain, because pretraining collections were assembled for other purposes and may contain few recordings from acutely brain-injured patients, and a recent critical review has questioned how EEG foundation models are evaluated for clinical use.^13^

We therefore asked whether frozen UBM representations of routinely recorded EEG, combined with simple read-outs and without fine-tuning, predict 30-day mortality after ICH or TBI better than a conventional set of quantitative EEG (qEEG) features, and whether either adds to structured clinical variables. The same feature pipeline was pre-registered for a separate evaluation in comatose survivors of cardiac arrest.^17^ Here, models were developed in one hospital and validated once in a second hospital under a publicly deposited analysis plan.

## Methods

### Study Design and Data Source

This was a retrospective prognostic modeling study using the Harvard Electroencephalography Database (HEEDB, version 4.1; Brain Data Science Platform; doi:10.60508/k85b-fc87), which contains clinical EEG recordings from four Boston hospitals linked by a study identifier to structured electronic health records.^18,19^ We used the two adult hospitals with linked records in the release (site codes S0001 and S0002). The hospitals are not named in the release; we refer to them as hospital A (development) and hospital B (external validation). The statistical analysis plan (version 1.0) was finalized and hashed after eligible patients had been counted and before any EEG feature was computed; the plan and the analysis code were publicly deposited before any outcome field was read (doi:10.5281/zenodo.25111107).^20^ Deviations and analyses added after external evaluation are listed in Supplementary Methods S1. Reporting follows the TRIPOD+AI statement (checklist at the end of this manuscript).^21^

### Participants

Eligible admissions were identified from structured diagnosis codes; no clinical free text was used. A qualifying admission carried a code for ICH (ICD-10 I61) or for acute intracranial injury (ICD-10 S06 with an initial-encounter or no seventh character), excluding admissions whose only such codes denoted concussion (S06.0). Patients with both were assigned to the ICH group. The index admission was each patient’s first qualifying admission. Patients aged 18 years or older were included if an EEG recording started between admission and the earlier of discharge or 14 days after admission; the first such recording was the index EEG. Patients with fewer than fifteen usable 8-second windows (2 minutes) of EEG were excluded.

### Outcomes

The primary outcome was death from any cause within 30 days of the start of the index EEG. Follow-up was anchored at EEG start because this is when an EEG-based prediction would be made. The date of death was the earlier of the date recorded in the electronic health record and the date in the linked Massachusetts death registry field; patients without a recorded date were considered alive. Patients whose index EEG started less than 30 days before the end of the data extract were excluded from the 30-day analysis. Secondary outcomes were in-hospital death (death on or before the day after discharge) and death within 1 year (with the corresponding 365-day rule). Outcome fields were read only after all EEG features had been computed and their files hashed.

### Clinical Predictors

Clinical predictors were those available at the start of EEG recording: age, sex, diagnosis group, days from admission to EEG, EEG type (long-term monitoring or other), intensive care unit location at EEG start (from admission–discharge–transfer records), and the number of Charlson comorbidity categories (Quan ICD-10 coding algorithm) recorded within the same health system before the index admission.^22^ The Glasgow Coma Scale, hematoma volume and imaging findings are not available as structured fields, and medication records were not used. Missing values were imputed with the development median with a missing-value indicator; only intensive care unit location had missing values (≤10 patients).

### EEG Processing and Feature Sets

HEEDB stores each recording as a single European Data Format file. For each of the first 24 hours of the index EEG we retrieved the last 5 minutes by byte-range access; a final partial hour was used if it lasted at least 5 minutes. Recordings without the standard 10–20 scalp electrodes or stored as discontinuous files were not used. Signals were re-referenced to the 18-channel longitudinal bipolar montage and divided into 8-second windows. A window was rejected if any sample was missing or if more than 30% of channels were flat (standard deviation <0.5 µV) or saturated (peak-to-peak amplitude >1,000 µV). Up to 30 accepted windows, spread evenly across each clip, were retained.

Each accepted window was passed through the publicly released UBM base encoder (12 layers, width 768, 85 million parameters; checkpoint v0.1) with the preprocessing used in pretraining, which includes per-channel robust amplitude scaling.^16^ The model weights were not modified. Token embeddings were averaged within each window and windows within each clip, giving one 768-dimensional vector per recording hour. The EEG pretraining datasets listed in the released configuration include no Brain Data Science Platform dataset; they include unlabeled sleep recordings from one Boston hospital, so overlap of individuals cannot be excluded, although no outcome labels were used in pretraining. On the same accepted windows we computed 18 conventional qEEG features describing relative band power, total power, suppression, spectral edge frequency, spectral entropy, amplitude variability, complexity, hemispheric asymmetry, interchannel correlation and power variability (Supplementary Methods S2). Clip-level features were aggregated either as the mean over all clips (MEAN) or as the most recent clip (LAST); predictions therefore used EEG from up to 24 hours after EEG start.

### Model Development and Selection

Five predictor sets were compared: clinical variables, qEEG, UBM, qEEG plus clinical variables, and UBM plus clinical variables. For each set we considered two read-outs: L2-penalized logistic regression with the penalty chosen by internal fivefold cross-validation, and histogram gradient boosting with fixed hyper-parameters (depth 3, learning rate 0.05, 300 iterations). For each set, the aggregation and read-out with the highest fivefold cross-validated area under the receiver operating characteristic curve (AUROC) in hospital A were selected by a rule fixed in advance. The selection file was hashed, and the selected models were then refitted on all hospital A patients and applied once to hospital B. Analyses within the ICH and TBI groups refitted the selected configurations in the corresponding hospital A group.

### Statistical Analysis

The primary endpoint was the external AUROC for 30-day mortality of UBM plus clinical variables compared with qEEG plus clinical variables, tested with a paired patient-level bootstrap (2,000 resamples) and DeLong’s test.^23^ With about 80 expected events in hospital B, the standard error of a paired AUROC difference was expected to be about 0.03, so differences smaller than about 0.09 could not be reliably detected. Pre-specified secondary contrasts were UBM plus clinical variables versus clinical variables alone and UBM versus qEEG; these contrasts, and the primary contrast, were repeated within the ICH and TBI groups and for the secondary outcomes, with Holm adjustment within each family. Bootstrap P values are reported unless stated otherwise. We also report calibration-in-the-large (intercept with slope fixed at 1), calibration slope and Brier score,^24^ before and after intercept-only recalibration in hospital B; decision curves;^25^ and sensitivity and false-positive rate at a threshold fixed in cross-validated development predictions for 95% specificity. Pre-specified sensitivity analyses (DeLong P values) were reversal of the validation direction; restriction to EEG started within 72 hours of admission, to patients in the intensive care unit at EEG start, and to long-term monitoring; exclusion of deaths within 24 hours of EEG start; and a negative control in which the selected UBM plus clinical configuration was cross-validated in hospital A 100 times on permuted labels, with performance scored against the true labels. Analyses added after external evaluation at pre-submission review are labeled post hoc (Supplementary Methods S1). In accordance with the data provider’s practice, counts between 1 and 10 are not shown. Analyses used Python 3.12.10 with scikit-learn 1.10.0, PyTorch 2.14.1, MNE-Python 1.13.2 and NumPy 2.5.5 (Supplementary Methods S2).

### Ethics and Use of Artificial Intelligence

HEEDB is de-identified in accordance with the Health Insurance Portability and Accountability Act Safe Harbor standard, with dates shifted consistently within each patient, and is released only to credentialed researchers under a data use agreement that prohibits re-identification.^19^ Data were obtained under this agreement, and the research scope was notified to the platform before analysis. Because only de-identified data released under a data use agreement were analyzed, separate local institutional review board approval was not required. For this type of study, formal consent is not required. All analyses ran on a local workstation. Claude (Anthropic) was used to write and test analysis code, search for and verify references, draft and edit text and simulate pre-submission peer review; it had no access to individual-level data. The author reviewed all output and takes full responsibility for the content.

## Results

### Patients and EEG

Of 1,340 eligible patients, 39 were excluded, mainly because fewer than 15 usable EEG windows were available, leaving 1,301 analyzed patients: 795 in hospital A and 506 in hospital B (Fig. 1). Age, the proportion with long-term monitoring and the proportion in the intensive care unit at EEG start were similar in the two hospitals, whereas ICH was more frequent in hospital B (50.4% vs 41.5%; Table 1). In the TBI group, traumatic subdural hematoma codes were present in 71% of patients in hospital A and 77% in hospital B (Supplementary Table S4). The amount of usable EEG differed markedly: the median number of recording hours with usable EEG was 1 (interquartile range [IQR] 1–8) in hospital A and 13 (1–19) in hospital B, because long-term recordings in hospital A were frequently stored as several consecutive sessions (median index-session length 1.8 vs 18.8 hours for long-term monitoring). Consequently, the most recent clip came from recording hour 2 (IQR 1–9) in hospital A and hour 14 (1–20) in hospital B, a median of 1.4 and 2.3 days after admission. Thirty-day mortality was 19.4% (154/795) in hospital A and 16.2% (82/506) in hospital B.

**Fig. 1.**
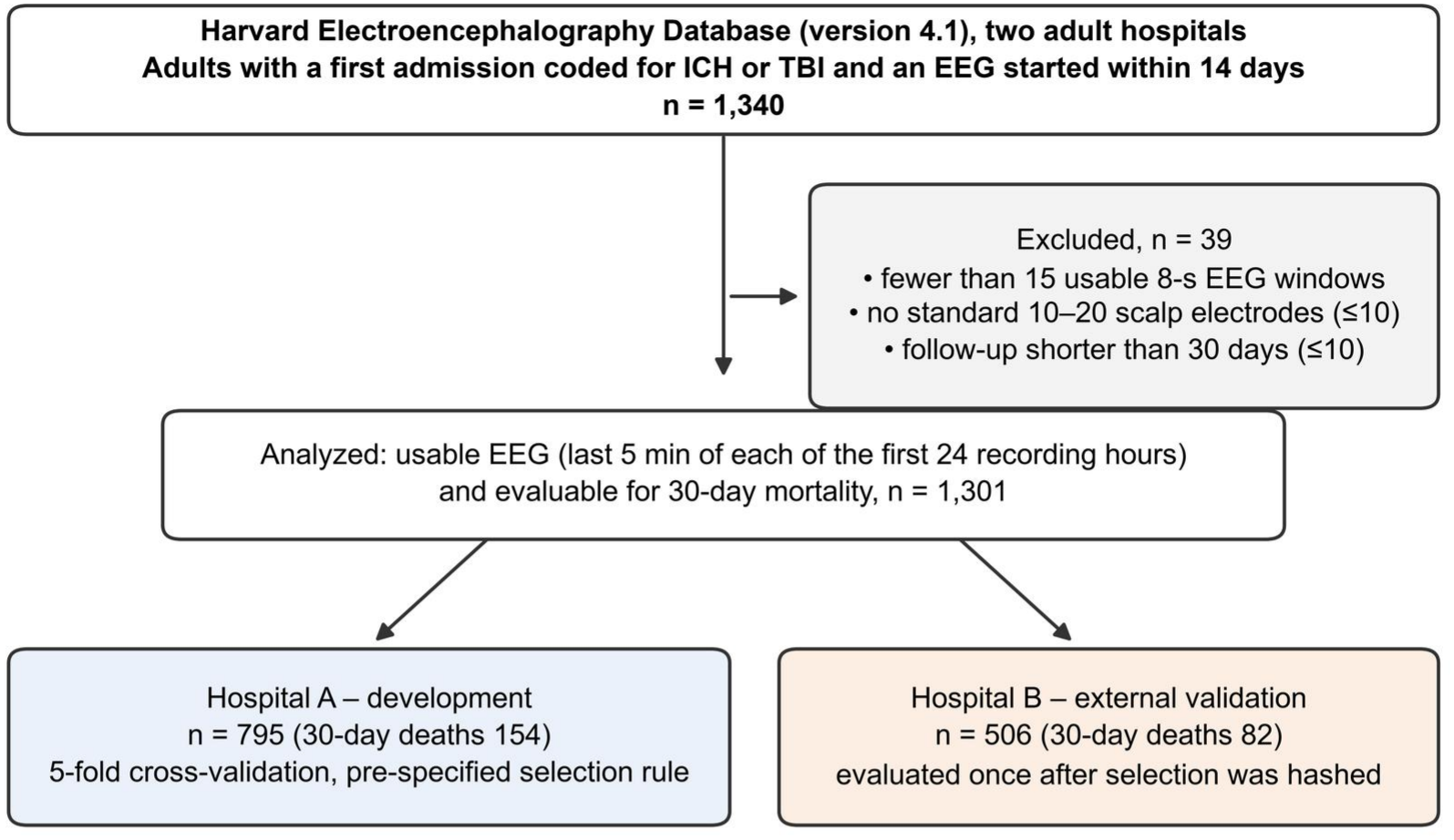
Study flow. EEG, electroencephalography; ICH, intracerebral hemorrhage; TBI, traumatic brain injury. Counts between 1 and 10 are shown as ≤10.

**Table 1.** Characteristics of the analyzed patients.

| **Characteristic** | **Hospital A (development) (n=795)** | **Hospital B (external validation) (n=506)** | **All (n=1,301)** |
|---|---|---|---|
| Age, years, median (IQR) | 67.7 (55.5–78.5) | 68.5 (56.2–78.9) | 68.2 (55.7–78.6) |
| Male sex, n (%) | 478 (60.1) | 319 (63.0) | 797 (61.3) |
| Intracerebral hemorrhage, n (%) | 330 (41.5) | 255 (50.4) | 585 (45.0) |
| Traumatic brain injury, n (%) | 465 (58.5) | 251 (49.6) | 716 (55.0) |
| Days from admission to EEG, median (IQR) | 1.0 (0.5–2.6) | 1.7 (0.8–3.8) | 1.2 (0.6–3.0) |
| Long-term monitoring EEG, n (%) | 511 (64.3) | 332 (65.6) | 843 (64.8) |
| ICU at EEG start, n (%) | 549 (69.1) | 343 (67.8) | 892 (68.6) |
| ICU location unknown, n | 0 | ≤10 | ≤10 |
| Charlson categories, median (IQR) | 1 (0–2) | 0.5 (0–2) | 1 (0–2) |
| Any prior Charlson category, n (%) | 405 (50.9) | 253 (50.0) | 658 (50.6) |
| Recording hours with usable EEG, median (IQR) | 1 (1–8) | 13 (1–19) | 2 (1–16) |
| Accepted 8-s windows, median (IQR) | 37 (31–285) | 423 (36–697) | 68 (32–555) |
| Death within 30 days, n (%) | 154 (19.4) | 82 (16.2) | 236 (18.1) |
| In-hospital death, n (%) | 120 (15.1) | 63 (12.5) | 183 (14.1) |
| Death within 1 year, n (% of followed) | 230 (30) | 150 (30) | 380 (30) |
| Death within 30 days, ICH, n (%) | 64 (19.4) | 46 (18.0) | 110 (18.8) |
| Death within 30 days, TBI, n (%) | 90 (19.4) | 36 (14.3) | 126 (17.6) |

Analyzed patients are those with usable EEG who were evaluable for 30-day mortality. Counts between 1 and 10 are shown as ≤10. Percentages for 1-year death are of patients with at least 1 year of follow-up and are rounded to whole numbers. Recording hours with usable EEG are the number of hourly 5-minute clips (maximum 24) that contained at least one accepted window. EEG, electroencephalography; ICH, intracerebral hemorrhage; ICU, intensive care unit; IQR, interquartile range; TBI, traumatic brain injury.

### Model Selection

In cross-validation within hospital A (Table 2), the selected configurations achieved AUROCs of 0.630 (clinical variables), 0.693 (qEEG), 0.651 (UBM), 0.727 (qEEG plus clinical variables) and 0.670 (UBM plus clinical variables). The most recent clip was selected for every EEG-based set, and gradient boosting was selected for both combined sets.

**Table 2.** Model selection in hospital A and external performance for 30-day mortality in hospital B.

| **Predictor set** | **Selected configuration** | **Development CV AUROC (highest of candidates)** | **External AUROC (95% CI)** | **Calibration intercept** | **Calibration slope** | **Brier score** | **Sensitivity / FPR at 95% development specificity** |
|---|---|---|---|---|---|---|---|
| Clinical variables | Logistic regression | 0.630 | 0.698 (0.639–0.760) | −0.21 | 1.28 | 0.127 | 39.0% / 17.2% |
| qEEG | LAST, gradient boosting | 0.693 | 0.675 (0.612–0.736) | −0.21 | 0.44 | 0.139 | 20.7% / 6.8% |
| UBM | LAST, logistic regression | 0.651 | 0.661 (0.596–0.721) | −0.28 | 0.92 | 0.133 | 25.6% / 13.2% |
| qEEG + clinical variables | LAST, gradient boosting | 0.727 | 0.718 (0.658–0.778) | −0.15 | 0.52 | 0.131 | 23.2% / 7.3% |
| UBM + clinical variables | LAST, gradient boosting | 0.670 | 0.696 (0.635–0.753) | 0.18 | 0.49 | 0.134 | ≤10/82 / 4.5% |

Development: hospital A, n=795 (154 deaths). External validation: hospital B, n=506 (82 deaths). Primary comparison, UBM + clinical variables versus qEEG + clinical variables: difference −0.022 (95% CI −0.085 to 0.041; bootstrap P=0.49; DeLong P=0.50). Calibration is shown before recalibration. For clinical variables, aggregation does not apply. AUROC, area under the receiver operating characteristic curve; CI, confidence interval; CV, fivefold cross-validation; FPR, false-positive rate; LAST, most recent clip; MEAN, mean over clips; qEEG, quantitative electroencephalography; UBM, Universal Brain Model.

### Primary Endpoint

In hospital B, the AUROC for 30-day mortality was 0.696 (95% CI 0.635–0.753) for UBM plus clinical variables and 0.718 (0.658–0.778) for qEEG plus clinical variables (paired difference −0.022, 95% CI −0.085 to 0.041; bootstrap P=0.49; DeLong P=0.50; Fig. 2). Clinical variables alone achieved 0.698 (0.639–0.760). Adding UBM did not improve on clinical variables (difference −0.003, −0.067 to 0.061; P=0.95), nor did adding qEEG (difference 0.019, −0.047 to 0.089; P=0.55). Without clinical variables, the AUROC was 0.661 (0.596–0.721) for UBM and 0.675 (0.612–0.736) for qEEG (difference −0.014, −0.078 to 0.050; P=0.67). Holm-adjusted P values for both secondary contrasts were 1.0. Cross-validated discrimination in hospital A did not consistently predict external discrimination (differences between external and development AUROC −0.018 to 0.068).

**Fig. 2.**
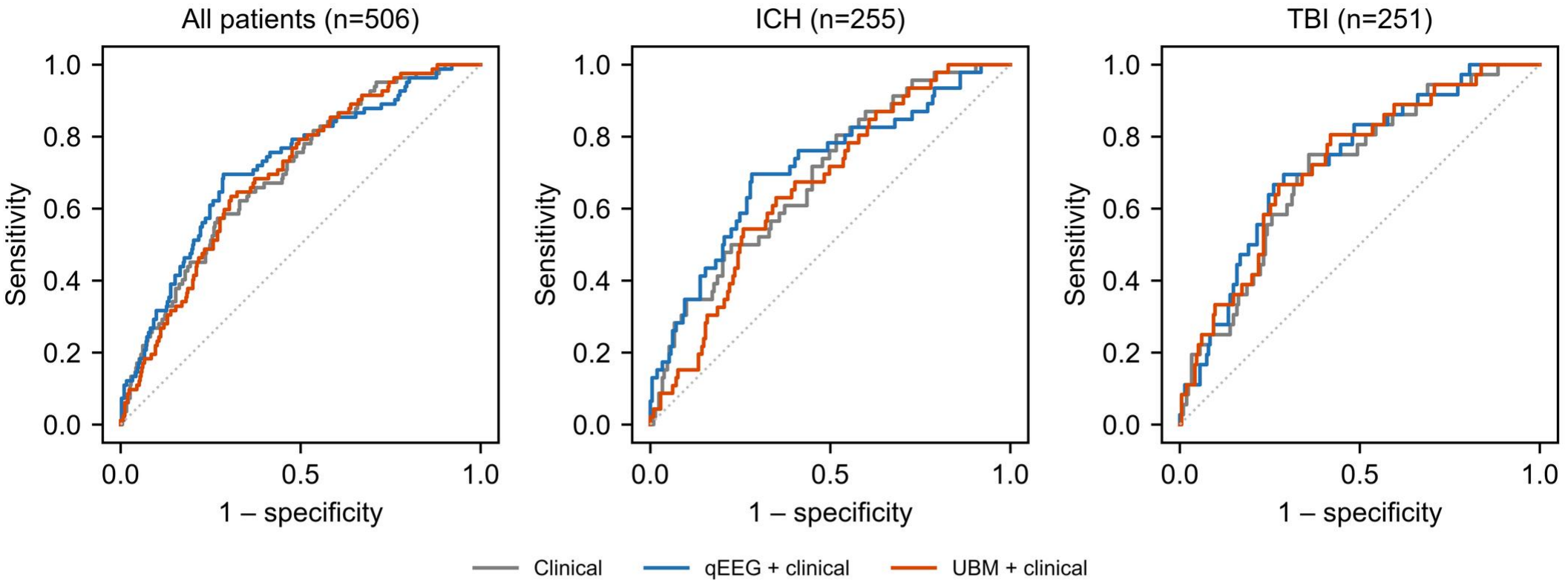
Receiver operating characteristic curves for 30-day mortality in the external validation hospital (hospital B), in all patients and by diagnosis group. Curves are shown for clinical variables, quantitative EEG plus clinical variables and Universal Brain Model representations plus clinical variables; diagnosis-group curves are from models refitted within each group in hospital A. ICH, intracerebral hemorrhage; qEEG, quantitative electroencephalography; TBI, traumatic brain injury; UBM, Universal Brain Model.

### Calibration, Clinical Utility and Diagnosis Groups

Both combined models, which used gradient boosting, were overconfident in hospital B, with calibration slopes of 0.49 (UBM plus clinical variables) and 0.52 (qEEG plus clinical variables), compared with 1.28 for clinical variables; Brier scores were 0.134, 0.131 and 0.127, respectively (Fig. 3; Table 2). Pre-specified intercept-only recalibration, which cannot change the slope, gave Brier scores of 0.136, 0.129 and 0.127; post hoc logistic recalibration (intercept and slope, cross-validated in hospital B) gave 0.129, 0.124 and 0.128. Net benefit differences between models were small (at most 0.03) and not formally tested; qEEG plus clinical variables had slightly higher net benefit than the clinical model at thresholds of about 0.09–0.29; the net benefit of both combined models fell to zero or below at thresholds above about 0.30–0.33, and that of the clinical model above about 0.41. Because the combined models were miscalibrated, these differences would be expected to change after recalibration. Development thresholds did not transport: at the threshold set for 95% specificity in hospital A, the false-positive rate in hospital B was 17.2% for clinical variables, 7.3% for qEEG plus clinical variables and 4.5% for UBM plus clinical variables, and the last identified ≤10 of 82 deaths. Within diagnosis groups, clinical variables achieved the highest AUROC: 0.684 (0.601–0.769) in ICH (n=255; 46 deaths) versus 0.581 (0.492–0.667) for UBM plus clinical variables and 0.605 (0.510–0.691) for qEEG plus clinical variables, and 0.721 (0.631–0.803) in TBI (n=251; 36 deaths) versus 0.654 (0.563–0.739) and 0.674 (0.578–0.772). In ICH, UBM plus clinical variables was lower than clinical variables alone (difference −0.103, −0.205 to −0.001; P=0.045; Holm-adjusted P=0.27); no other pre-specified within-group contrast had an unadjusted P below 0.2 (Supplementary Table S5).

**Fig. 3.**
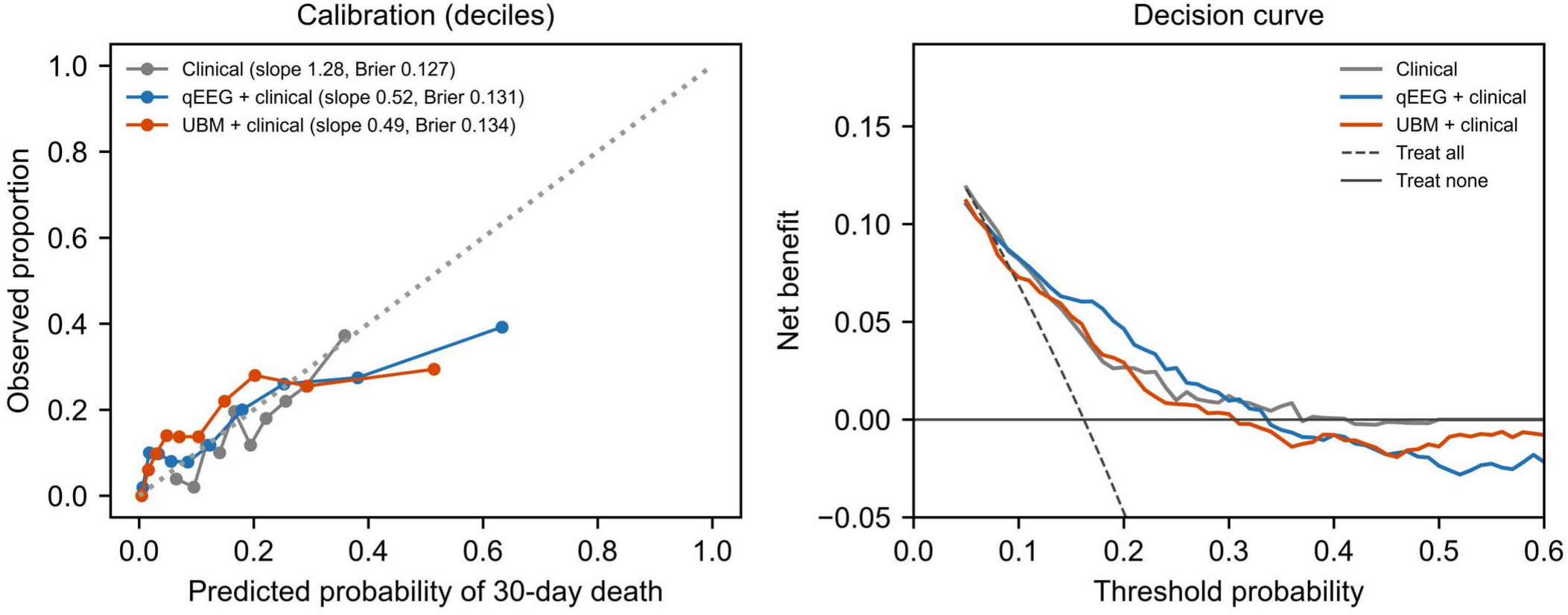
Calibration and decision curves for 30-day mortality in the external validation hospital. Left, observed proportion of deaths by decile of predicted probability, with calibration slopes (on the logit scale) and Brier scores. Right, net benefit across threshold probabilities from 0.05 to 0.60, compared with treating all or no patients as high risk. qEEG, quantitative electroencephalography; UBM, Universal Brain Model.

### Secondary Outcomes and Sensitivity Analyses

For in-hospital death (63 deaths in hospital B), AUROCs were 0.661 (0.590–0.731) for UBM plus clinical variables, 0.655 (0.577–0.732) for qEEG plus clinical variables and 0.699 (0.635–0.759) for clinical variables. For death within 1 year (150 deaths in hospital B among patients with 1 year of follow-up), they were 0.659 (0.606–0.711), 0.674 (0.619–0.724) and 0.717 (0.671–0.764); UBM plus clinical variables was lower than clinical variables alone (difference −0.058, −0.110 to −0.009; P=0.017; Holm-adjusted P=0.10). None of the sensitivity analyses changed the primary comparison (Fig. 4): with the validation direction reversed, AUROCs for UBM plus clinical versus qEEG plus clinical variables were 0.627 versus 0.666 (P=0.14); for EEG started within 72 hours, 0.700 versus 0.698 (P=0.94); in the intensive care unit, 0.645 versus 0.678 (P=0.38); for long-term monitoring, 0.631 versus 0.650 (P=0.64); and after excluding deaths within 24 hours, 0.697 versus 0.710 (P=0.68). With permuted development labels, the mean cross-validated AUROC was 0.49 (2.5th–97.5th percentile 0.43–0.55).

**Fig. 4.**
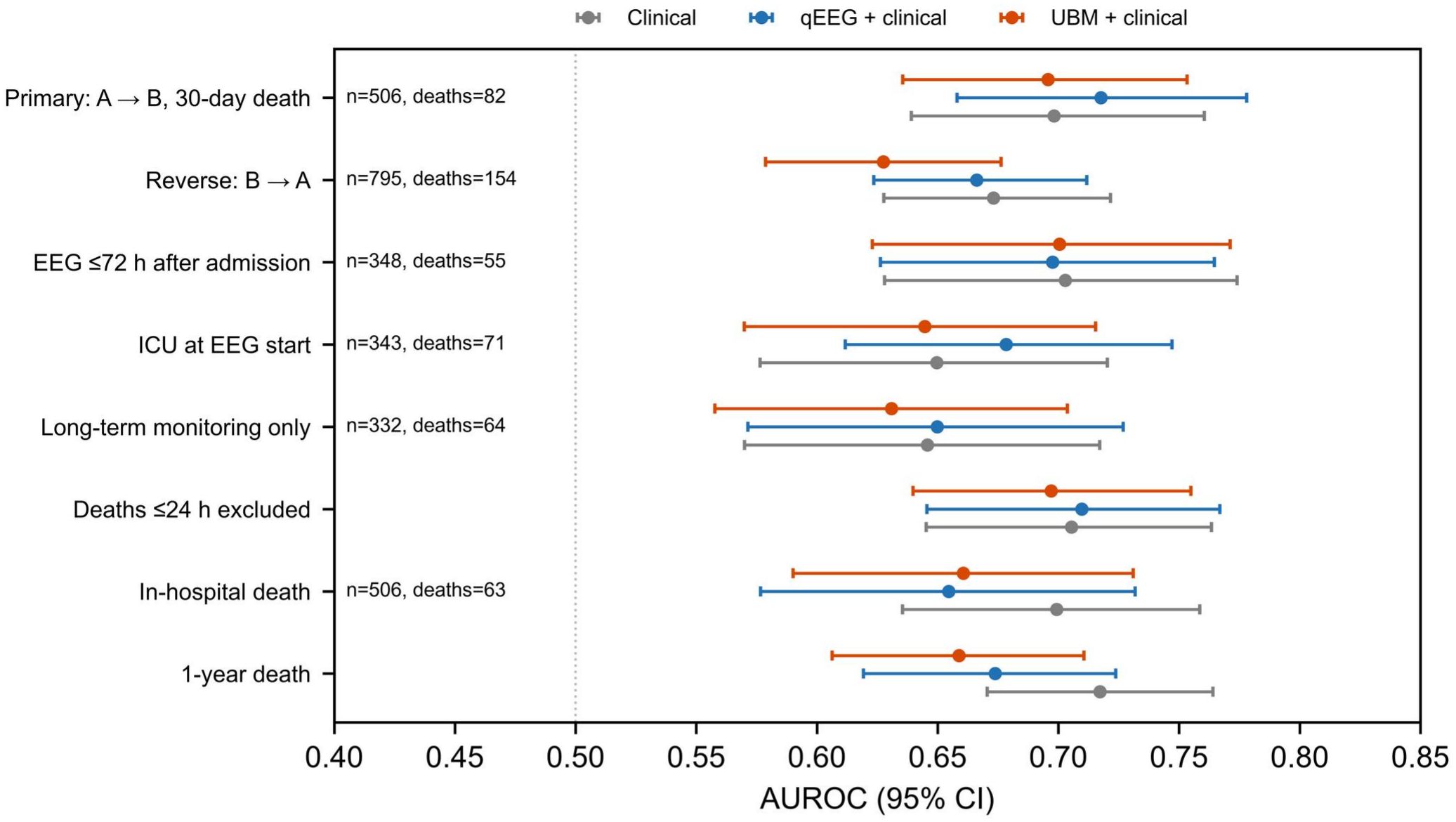
Area under the receiver operating characteristic curve (AUROC) with 95% confidence intervals for clinical variables, quantitative EEG plus clinical variables and Universal Brain Model plus clinical variables in the primary analysis, pre-specified sensitivity analyses and secondary outcomes. The reverse analysis used hospital B for development and hospital A for validation. EEG, electroencephalography; ICU, intensive care unit; qEEG, quantitative electroencephalography; UBM, Universal Brain Model.

### Post Hoc Analyses

Among all candidate configurations (Supplementary Table S1), logistic regression versions of the combined models were better calibrated (slopes 0.96–1.22) than the selected gradient-boosting versions; the highest external AUROCs were 0.705 for UBM plus clinical variables (MEAN, logistic regression) and 0.737 for qEEG plus clinical variables (MEAN, logistic regression). Using the first usable clip in both hospitals (Supplementary Table S2), the AUROC was 0.667 (0.608–0.724) for UBM plus clinical variables and 0.679 (0.608–0.746) for qEEG plus clinical variables. Restricting hospital B to the 295 patients with at least 6 usable hours (57 deaths), the AUROCs were 0.644 and 0.657, against 0.687 for clinical variables; restricting both hospitals gave similar results. Adding amplitude and suppression features to UBM plus clinical variables did not improve discrimination (0.671 with logistic regression). In hospital A, UBM embeddings predicted relative band powers (Supplementary Table S3) and spectral edge frequency well (cross-validated R² 0.86–0.99) but suppression fractions poorly (R² 0.17) and total power moderately (R² 0.46).

## Discussion

In this study of 1,301 adults with ICH or TBI who underwent EEG, frozen representations from a publicly released brain foundation model did not predict 30-day mortality better than conventional qEEG features, and neither EEG representation improved on structured clinical variables in an external hospital. The findings were similar for secondary outcomes, within each diagnosis group and in pre-specified sensitivity and post hoc analyses, and the permutation control showed that the development pipeline did not produce spurious discrimination. The precision of the comparisons was limited by 82 events in the validation hospital: the data are compatible with UBM plus clinical variables being up to about 0.09 lower or 0.04 higher than qEEG plus clinical variables, and up to about 0.06 higher than clinical variables alone.

Several explanations are plausible. First, the representation was used without adaptation, and its preprocessing scales each channel’s amplitude. In our data the embeddings captured spectral composition well, absolute power only moderately and suppression poorly, although these are among the most prognostic EEG properties in acute brain injury; adding them back did not, however, improve prediction. Averaging over channels and windows also removed lateralized information in both feature sets, and the bipolar montage differs from the predominantly referential recordings used for pretraining. Models trained directly on large clinical EEG collections may be better suited to prognostic tasks.^14,15^ Second, the EEG sample was short, and it was not the same measurement in the two hospitals. Only the last 5 minutes of each recording hour were used, and because long recordings in hospital A were stored as separate sessions, the analyzed clip came from the first recording hours in hospital A but from about the 14th hour in hospital B. This measurement shift, together with the differing case mix, plausibly explains why cross-validated performance in hospital A did not predict external performance and why the reverse validation performed worse. Prognostically relevant information may also lie in the evolution of background activity and in the burden of periodic and rhythmic patterns over days,^4,6,7^ which a single clip does not capture; using the first clip in both hospitals or restricting to patients with longer recordings did not, however, change the conclusions. Third, EEG may add little to the outcome studied. Thirty-day mortality after ICH and TBI is shaped by age, comorbidity, lesion size and location, and decisions to limit treatment,^1–3^ none of which is directly reflected in a short EEG sample. Prior studies in which EEG improved prediction after TBI used continuous EEG from the first several days, predicted functional outcome at 12 months and compared EEG with a full clinical, radiological and laboratory score;^6,7^ in a mixed cohort, EEG features predicted survival, but adding clinical variables did not improve prediction.^8^ Our TBI group consisted mainly of patients with subdural hematoma rather than the moderate to severe TBI of those studies.

Mortality after ICH and TBI is strongly influenced by decisions to withdraw life-sustaining therapy, which may themselves be informed by EEG findings and by sedation. A model trained on such outcomes partly predicts clinicians’ decisions, and it cannot be used to inform those decisions without circularity. The 30-day mortality in our ICH group (18.8%) was lower than the one-month case fatality reported in population-based studies,^1^ which suggests that patients who underwent EEG were selected toward those receiving active treatment. The decision curve and high-specificity threshold analyses were pre-specified as descriptive measures and are not intended to support limitation of therapy.

The miscalibration of both gradient-boosted combined models in the validation hospital illustrates a further point. The pre-specified selection rule considered discrimination only and chose gradient boosting for both combined sets; the corresponding logistic regression models were well calibrated and similar in discrimination. Any EEG-based prognostic model for acute brain injury will require recalibration and external validation before clinical use. At present, neither qEEG nor frozen foundation model features derived from brief EEG samples should be used to estimate mortality after ICH or TBI.

Strengths of this study include an analysis plan fixed before features were computed and publicly deposited with the code before outcomes were read, a hashed selection step before a single external evaluation, a direct comparison with conventional qEEG on the same EEG windows, consistent results across pre-specified sensitivity analyses, and a negative control. The cohort is larger than most previous EEG prognostic studies in ICH and TBI.

This study has limitations. Diagnoses were identified from administrative codes, which may misclassify some patients and do not convey severity. The Glasgow Coma Scale, imaging findings, sedation and treatment-limitation decisions were not available as structured data, so the clinical model was weak, EEG features may partly reflect sedation rather than injury severity, and the incremental value of EEG over a full clinical assessment could not be assessed. Patients who undergo EEG are a selected group, and EEG timing and duration reflected clinical practice rather than a protocol; about one-third of recordings were routine rather than long-term studies. The artifact rule removed only missing, flat and saturated signals, not muscle or movement artifact. The index session was much shorter in hospital A than in hospital B for reasons of data storage, and analyses that pool all sessions in the first days of admission may reach different conclusions. Mortality was ascertained from hospital records and a linked state registry field, so deaths outside Massachusetts may have been missed, which would bias discrimination only if missed deaths were related to the predictors. Health inequalities and model fairness were not assessed beyond the two diagnosis groups. Finally, only one foundation model checkpoint, one input pipeline and simple read-outs were evaluated; fine-tuned, supervised or spatially resolved models may perform better.

## Conclusions

Frozen representations from a publicly released brain foundation model, derived from brief EEG samples with simple read-outs, did not improve prediction of 30-day mortality after ICH or TBI over conventional qEEG or structured clinical variables. Future work should evaluate task-adapted models on longer EEG recordings together with clinical severity and imaging data, with recalibration and external validation before any clinical application.

## 1. Compliance with instructions

The manuscript complies with all instructions to authors of *Neurocritical Care*.

## 2. Author contributions

Peng Chan Huang conceived and designed the study, obtained data access, wrote and ran the analysis code, interpreted the results, drafted and revised the manuscript, and approved the final version.

## 3. Authorship

The authorship requirements have been met, and the final manuscript was approved by the author.

## 4. Prior publication

This manuscript has not been published elsewhere and is not under consideration by another journal. The analysis plan and code were deposited publicly at Zenodo before outcome data were accessed (doi:10.5281/zenodo.25111107).

## 5. Ethics

This retrospective study analyzed de-identified data from the Harvard Electroencephalography Database, released by the Brain Data Science Platform under a credentialed data use agreement that prohibits re-identification. Because only de-identified data released under a data use agreement were analyzed, separate institutional review board approval was not required. For this type of study, formal consent is not required. The study adhered to the ethical principles of the Declaration of Helsinki and its later amendments.

## 7. Reporting checklist

The study is reported in accordance with the TRIPOD+AI statement; the completed checklist is included at the end of the manuscript.

## 9. Use of artificial intelligence

Claude (Anthropic) was used to write and test analysis code, search for and verify references, draft and edit the manuscript text, and simulate pre-submission peer review. It had no access to individual-level data; all analyses of patient data ran on a local workstation. The author reviewed and verified all output and takes full responsibility for the accuracy, integrity and originality of the content.

## Data availability

HEEDB is available to credentialed users from the Brain Data Science Platform (doi:10.60508/k85b-fc87); the data use agreement does not permit redistribution. The Universal Brain Model weights are available from Hugging Face (facebook/universal-brain-base). The analysis plan and code are available at Zenodo (doi:10.5281/zenodo.25111107).

## TRIPOD+AI Checklist

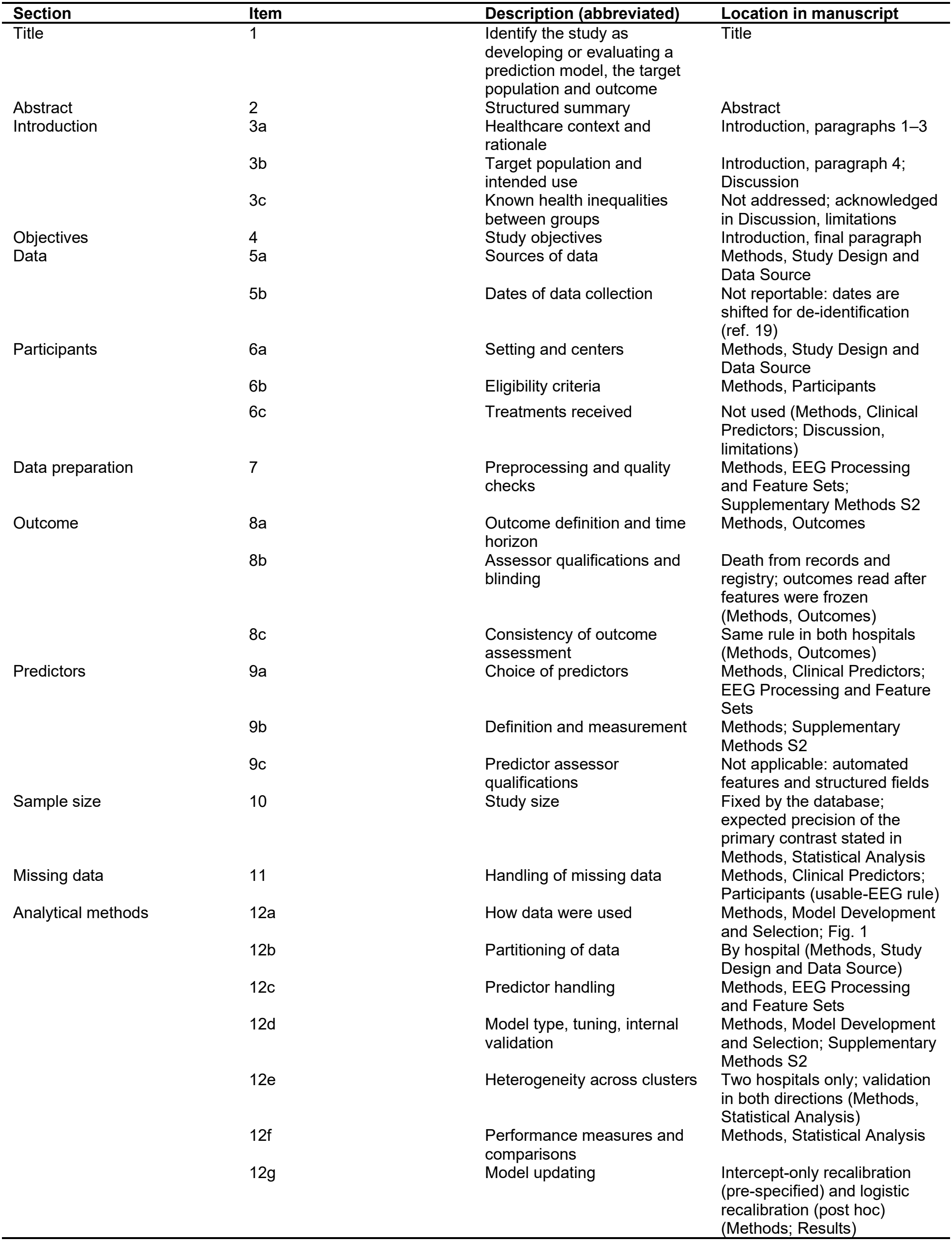
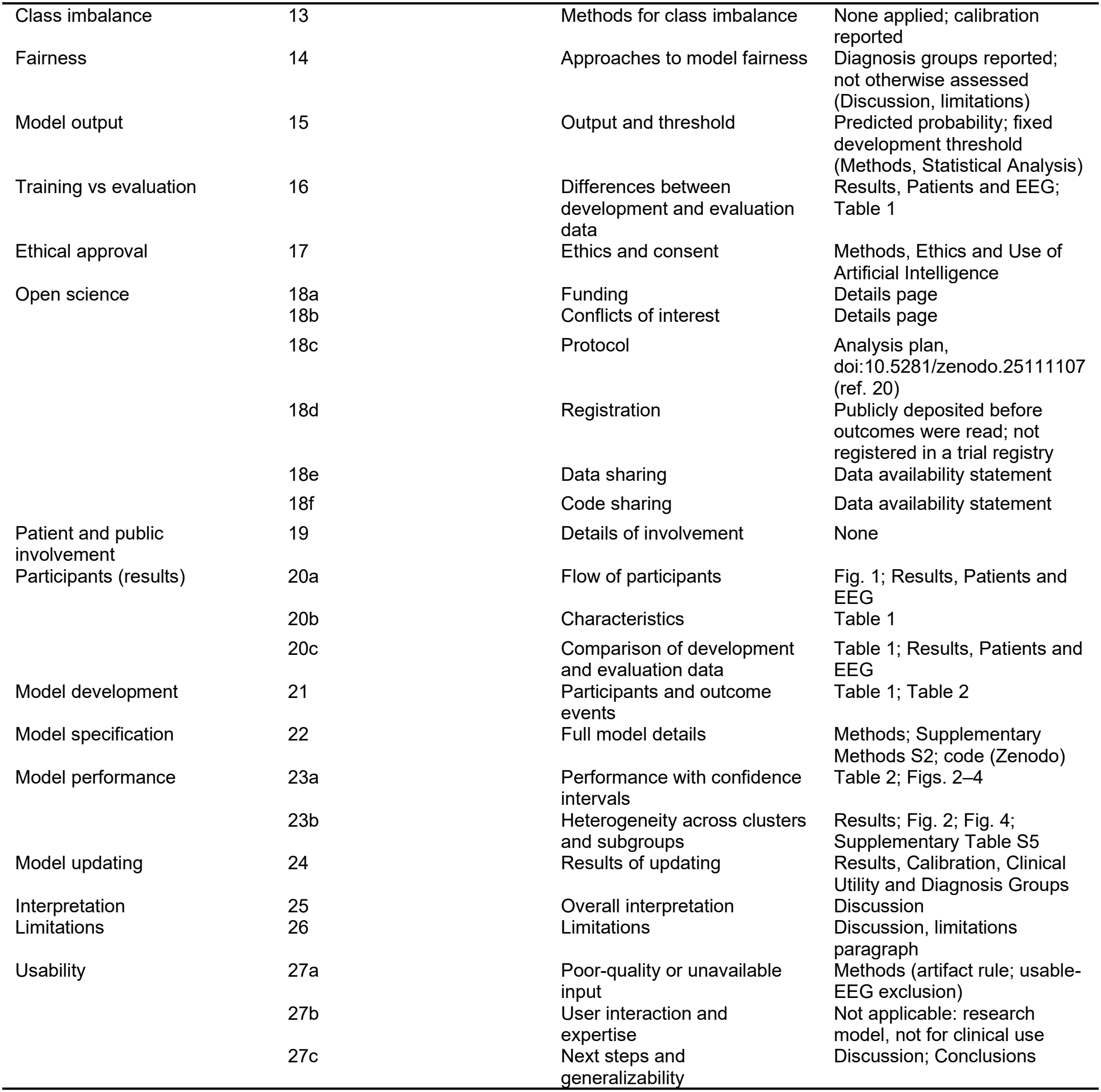

