## Supplementary Material for "Frozen Brain Foundation Model Representations of Electroencephalography and 30-Day Mortality After Intracerebral Hemorrhage and Traumatic Brain Injury"

Peng Chan Huang

#### Supplementary Methods S1. Analysis plan, timeline and deviations

**Timeline (Taipei time, 12 December 2026).**

| Time | Step |
| --- | --- |
| Before 10:57 | Eligible patients were counted from structured diagnosis and encounter tables. No outcome field was read. |
| 10:57 | The statistical analysis plan (version 1.0) was finalized. The SHA-256 hash of the plan file (c08bbd53d38e8c9e9e01ea0877450cbc5ac6fce76961e75e40f68a0d6976c96b) and of the cohort-count file were recorded. |
| After 10:57 | EEG feature extraction began. |
| 11:23 | The plan and the complete analysis code were published at Zenodo (doi:10.5281/zenodo.25111107). |
| 19:14 | After all feature files had been written, their SHA-256 manifest was recorded (manifest hash 6c43059e7ece09e2f03e16c4eb656f491f517b858cd9573649366dbf1c0eb54b), and only then were the death and discharge fields read. |
| 19:15 | Model selection was completed in hospital A. The selection file was hashed (c0b5818048f61dae08db57cb3dc6b7135875720c59ce915e2e4d7127148462e3). |
| Afterwards | Hospital B was evaluated once. |

**Changes made before the plan was finalized (no outcome data had been read):**

- The minimum amount of usable EEG was lowered from 10 to 2 minutes (15 accepted 8-second windows).
- A planned secondary outcome, discharge to home, was dropped because the released structured tables contain no discharge destination.
- Follow-up rules for 30-day and 1-year outcomes were added.
- EEG type was added to the clinical predictors.

**Implementation notes after the plan was finalized and before outcomes were read:**

- Comorbidity counting was corrected to exclude diagnoses of the index admission. The first implementation had counted the qualifying ICH or TBI code as a prior diagnosis.
- Network time-outs during EEG retrieval were handled by retrying. Patients whose retrieval failed were re-run until every patient had either a feature file or a recorded reason for exclusion.
- In the code published at Zenodo, the line defining in-hospital death added one day to a missing discharge date after filling it with the largest representable timestamp, which caused an overflow error. The program therefore stopped before any outcome was written. The two operations were swapped; the definition is unchanged. All other code files are identical to the published versions.

**Deviations from the plan:**

- The plan specified Holm adjustment within each family of secondary analyses. In the first draft of this report it was applied only to family (a)–(b). It was added for families (c), diagnosis groups, and (d), secondary outcomes, at pre-submission review (Supplementary Table S5); no adjusted P value was below 0.05.

- The plan specified a missing-value indicator for clinical variables. Only intensive care unit location had missing values, so only one indicator was used.
- Patients excluded because their recordings did not carry standard 10–20 electrode labels are counted with the other exclusions in the flow diagram.

**Analyses added after external evaluation (post hoc).** At pre-submission review, three reviewers simulated with an AI tool (Methods) asked for the analyses below. All used the frozen features, predictions and outcomes; none changed the pre-specified analyses or their results.

- External performance of every candidate configuration (Supplementary Table S1).
- The first clip in both hospitals; restriction to patients with at least 6 usable hours in hospital B only, and in both hospitals; and amplitude and suppression features added to UBM plus clinical variables (Supplementary Table S2).
- A linear probe from UBM embeddings to each qEEG feature (Supplementary Table S3).
- ICD-10 S06 subcategories (Supplementary Table S4).
- The recording hour and day after admission of the analyzed clip (Results).
- Logistic recalibration (intercept and slope, fivefold cross-validated in hospital B) of the selected models (Results).

### Supplementary Methods S2. EEG processing, features and software

**EEG retrieval.**

- Each HEEDB session contains one European Data Format file. Header fields (number of signals, record duration, labels, physical and digital ranges) were read first. Only the byte ranges covering the required 5-minute clips were then retrieved and decoded to physical units (µV).
- Electrode labels were matched to the 19 standard 10–20 positions after removing prefixes such as "EEG" and reference suffixes. The labels T7, T8, P7 and P8 were treated as T3, T4, T5 and T6.
- Recordings were not used if they lacked any of these electrodes, had mixed sampling rates across them, or were stored as discontinuous files.
- Clips were re-referenced to the 18-channel longitudinal bipolar montage.

**Quantitative EEG features.** For each accepted 8-second bipolar window we computed the following 17 features:

- log relative power in the delta (0.5–4 Hz), theta (4–8 Hz), alpha (8–13 Hz) and beta (13–30 Hz) bands;
- log total power (0.5–30 Hz);
- the fraction of 0.5-second epochs with peak-to-peak amplitude below 5 µV and below 10 µV;
- 90% spectral edge frequency;
- normalized spectral entropy;
- log (theta+alpha)/delta power ratio;
- log standard deviation of amplitude;
- line length normalized by duration;
- Hjorth mobility and complexity;
- interhemispheric power asymmetry (brain symmetry index);
- mean absolute correlation between channels;
- kurtosis.

Features were averaged over channels and over windows within a clip. The variability of total power between windows of the clip was the eighteenth feature. The definitions and code are identical to those deposited for the companion cardiac arrest analysis.

**Universal Brain Model.**

- Weights: facebook/universal-brain-base, checkpoint v0.1. Hugging Face revision dacd78fe5461a94a094c3fbba84858eff74de3a7; SHA-256 of model.safetensors 43ff00ec3aa96ea2756def8be94512de01d24df99c53ed02903253e7ef3aad83.
- Package: universal-brain 0.1.1. Because flash variable-length attention is not available for PyTorch on Windows, the package's built-in scaled-dot-product attention path was used; the two paths are mathematically equivalent.
- Preprocessing: resampling to 200 Hz, band-pass 0.1–75 Hz, notch filters at 50 and 60 Hz, and per-channel robust scaling clipped at ±20. Bipolar channels were positioned at the midpoint of their two electrodes.
- Pretraining data: the EEG pretraining datasets in the released configuration include no Brain Data Science Platform dataset. They do include the unlabeled PhysioNet/Computing in Cardiology Challenge 2018 sleep recordings from Massachusetts General Hospital. Overlap of individuals with HEEDB therefore cannot be excluded, but no outcome labels were used in pretraining.

**Models.**

- Logistic regression: standardized features, L2 penalty, C chosen from 13 values between $10^{-4}$ and $10^2$ by inner fivefold cross-validation.
- Gradient boosting: histogram gradient boosting with maximum depth 3, learning rate 0.05 and 300 iterations.
- Shared settings: missing clinical values were imputed with the development median, and random seeds were fixed at 0.

**Software.** Python 3.12.10, scikit-learn 1.10.0, NumPy 2.5.5, MNE-Python 1.13.2 and PyTorch 2.14.1.

**Data handling.**

- All processing ran on a local workstation, and no individual-level data left it.
- Counts between 1 and 10 are suppressed in all tables and figures, following the data provider's practice.

### Supplementary Table S1. All candidate configurations (post hoc)

| Predictor set | Aggregation | Read-out | Development CV AUROC | External AUROC (95% CI) | Calibration slope | Brier score |
| --- | --- | --- | --- | --- | --- | --- |
| Clinical variables* | n/a | Logistic regression | 0.630 | 0.698 (0.639–0.760) | 1.28 | 0.127 |
| Clinical variables | n/a | Gradient boosting | 0.614 | 0.651 (0.585–0.715) | 0.46 | 0.135 |
| qEEG | MEAN | Logistic regression | 0.671 | 0.700 (0.636–0.759) | 0.99 | 0.129 |
| qEEG | MEAN | Gradient boosting | 0.688 | 0.687 (0.626–0.747) | 0.46 | 0.141 |
| qEEG | LAST | Logistic regression | 0.647 | 0.630 (0.567–0.690) | 0.69 | 0.137 |
| qEEG* | LAST | Gradient boosting | 0.693 | 0.675 (0.612–0.736) | 0.44 | 0.139 |
| UBM | MEAN | Logistic regression | 0.646 | 0.650 (0.587–0.712) | 1.53 | 0.133 |
| UBM | MEAN | Gradient boosting | 0.642 | 0.614 (0.553–0.676) | 0.30 | 0.146 |
| UBM* | LAST | Logistic regression | 0.651 | 0.661 (0.596–0.721) | 0.92 | 0.133 |
| UBM | LAST | Gradient boosting | 0.646 | 0.629 (0.569–0.692) | 0.31 | 0.148 |
| qEEG + clinical variables | MEAN | Logistic regression | 0.691 | 0.737 (0.675–0.794) | 1.22 | 0.124 |
| qEEG + clinical variables | MEAN | Gradient boosting | 0.720 | 0.712 (0.644–0.775) | 0.51 | 0.130 |
| qEEG + clinical variables | LAST | Logistic regression | 0.670 | 0.688 (0.624–0.750) | 1.03 | 0.130 |
| qEEG + clinical variables* | LAST | Gradient boosting | 0.727 | 0.718 (0.658–0.778) | 0.52 | 0.131 |
| UBM + clinical variables | MEAN | Logistic regression | 0.660 | 0.705 (0.642–0.763) | 0.96 | 0.128 |
| UBM + clinical variables | MEAN | Gradient boosting | 0.647 | 0.660 (0.596–0.724) | 0.41 | 0.136 |
| UBM + clinical variables | LAST | Logistic regression | 0.656 | 0.670 (0.604–0.729) | 1.00 | 0.131 |
| UBM + clinical variables* | LAST | Gradient boosting | 0.670 | 0.696 (0.635–0.753) | 0.49 | 0.134 |

*Configuration selected by the pre-specified rule. External results for non-selected configurations were computed after the external evaluation, at pre-submission review. AUROC, area under the receiver operating characteristic curve; CV, fivefold cross-validation; LAST, most recent clip; MEAN, mean over clips; qEEG, quantitative electroencephalography; UBM, Universal Brain Model.

### Supplementary Table S2. Post hoc analyses of EEG timing and amplitude

| Analysis | Validation n (deaths) | Clinical variables | qEEG + clinical variables | UBM + clinical variables | Difference, UBM + clinical vs qEEG + clinical (95% CI; P) |
| --- | --- | --- | --- | --- | --- |
| First usable clip in both hospitals | 506 (82) | 0.698 (0.639–0.760) | 0.679 (0.608–0.746) | 0.667 (0.608–0.724) | −0.012 (−0.083 to 0.054; $P=0.74$) |
| Validation restricted to ≥6 usable hours | 295 (57) | 0.687 (0.603–0.763) | 0.657 (0.577–0.735) | 0.644 (0.563–0.724) | −0.013 (−0.097 to 0.074; $P=0.79$) |
| Both hospitals restricted to ≥6 usable hours | 295 (57) | 0.619 (0.538–0.694) | 0.653 (0.574–0.731) | 0.613 (0.530–0.698) | −0.040 (−0.144 to 0.052; $P=0.40$) |

Selected read-outs were used. In the analysis restricted in both hospitals, hospital A had 234 patients (46 deaths), and calibration was unstable. Amplitude features added to clinical variables (external AUROC,

95% CI): UBM + amplitude + clinical, logistic regression: 0.671 (0.606–0.729); amplitude + clinical, logistic regression: 0.709 (0.652–0.768); UBM + amplitude + clinical, gradient boosting: 0.693 (0.629–0.753); amplitude + clinical, gradient boosting: 0.674 (0.609–0.739). Amplitude features were log total power, the fractions of 0.5-s epochs below 5 µV and 10 µV, and log amplitude standard deviation. Abbreviations as in Supplementary Table S1.

#### Supplementary Table S3. Linear probe from UBM embeddings to qEEG features (post hoc)

| qEEG feature | Cross-validated $R^2$ |
| --- | --- |
| Log relative delta power | 0.86 |
| Log relative theta power | 0.89 |
| Log relative alpha power | 0.97 |
| Log relative beta power | 0.99 |
| Log total power | 0.46 |
| Suppression fraction (<5 µV) | 0.17 |
| Suppression fraction (<10 µV) | 0.17 |
| 90% spectral edge frequency | 0.98 |
| Spectral entropy | 0.94 |
| Log (theta+alpha)/delta ratio | 0.95 |
| Log amplitude standard deviation | 0.58 |
| Line length | 0.59 |
| Hjorth mobility | 0.62 |
| Hjorth complexity | 0.52 |
| Brain symmetry index | 0.52 |
| Mean absolute interchannel correlation | 0.57 |
| Kurtosis | 0.01 |
| Power variability between windows | 0.33 |

Ridge regression from the 768-dimensional UBM embedding of the most recent clip to each qEEG feature of the same clip, fivefold cross-validation in hospital A. Abbreviations as in Supplementary Table S1.

### Supplementary Table S4. ICD-10 S06 subcategories of the index admission in the TBI group (post hoc)

| Subcategory | Hospital A | Hospital B |
| --- | --- | --- |
| Patients in TBI group, n | 465 | 251 |
| S06.0 Concussion | ≤10 | ≤10 |
| S06.2 Diffuse injury | ≤10 | ≤10 |
| S06.3 Focal injury (contusion) | 60 (13%) | 22 (9%) |
| S06.4 Epidural hemorrhage | 13 (3%) | ≤10 |
| S06.5 Traumatic subdural hemorrhage | 331 (71%) | 194 (77%) |
| S06.6 Traumatic subarachnoid hemorrhage | 42 (9%) | 16 (6%) |
| S06.8 Other specified intracranial injury | ≤10 | ≤10 |
| S06.9 Unspecified intracranial injury | 50 (11%) | 26 (10%) |
| S06.A Traumatic brain compression or herniation | ≤10 | ≤10 |
| ICH group with an acute S06 code | 27 (8%) | 30 (12%) |

Patients can have more than one subcategory. Percentages are of the TBI group (last row: of the ICH group). Counts between 1 and 10 are shown as ≤10.

### Supplementary Table S5. Contrasts within diagnosis groups and for secondary outcomes, with Holm adjustment

| Family | Analysis | Contrast | Difference in AUROC (95% CI) | Bootstrap P | Holm-adjusted P |
| --- | --- | --- | --- | --- | --- |
| (c) Diagnosis group | ICH, 30-day | UBM + clinical vs qEEG + clinical | −0.024 (−0.112 to 0.066) | 0.568 | 1.00 |
| (c) Diagnosis group | ICH, 30-day | UBM + clinical vs clinical | −0.103 (−0.205 to −0.001) | 0.045 | 0.27 |
| (c) Diagnosis group | ICH, 30-day | UBM vs qEEG | 0.025 (−0.070 to 0.123) | 0.615 | 1.00 |
| (c) Diagnosis group | TBI, 30-day | UBM + clinical vs qEEG + clinical | −0.020 (−0.133 to 0.088) | 0.672 | 1.00 |
| (c) Diagnosis group | TBI, 30-day | UBM + clinical vs clinical | −0.067 (−0.184 to 0.045) | 0.232 | 1.00 |
| (c) Diagnosis group | TBI, 30-day | UBM vs qEEG | 0.001 (−0.116 to 0.117) | 0.985 | 1.00 |
| (d) Secondary outcome | In-hospital death | UBM + clinical vs qEEG + clinical | 0.006 (−0.064 to 0.081) | 0.859 | 1.00 |
| (d) Secondary outcome | In-hospital death | UBM + clinical vs clinical | −0.039 (−0.107 to 0.036) | 0.320 | 1.00 |
| (d) Secondary outcome | In-hospital death | UBM vs qEEG | 0.015 (−0.050 to 0.080) | 0.625 | 1.00 |
| (d) Secondary outcome | 1-year death | UBM + clinical vs qEEG + clinical | −0.015 (−0.067 to 0.036) | 0.544 | 1.00 |
| (d) Secondary outcome | 1-year death | UBM + clinical vs clinical | −0.058 (−0.110 to −0.009) | 0.017 | 0.10 |
| (d) Secondary outcome | 1-year death | UBM vs qEEG | 0.029 (−0.030 to 0.087) | 0.316 | 1.00 |

Holm adjustment within each family, as specified in the analysis plan. Diagnosis-group models were refitted within each group in hospital A. Abbreviations as in Supplementary Table S1; ICH, intracerebral hemorrhage; TBI, traumatic brain injury.
